# Comparison of two recovery drinks on recovery of endurance and jump performance

**DOI:** 10.64898/2026.11.30.26366797

**Authors:** Kimmo Lajunen, Ella Koivuniemi, Katja Pahkala, Tero Vahlberg, Anu Turpeinen

## Abstract

**Background:** Recovery drinks are commonly used to support recovery between training sessions, but the effects of different carbohydrate sources on short-term performance recovery remain unclear. This study compared a newly developed recovery drink containing a glucose-galactose carbohydrate blend (Product 1) with a commercially available recovery drink containing primarily maltodextrin (Product 2). The aim was to evaluate their effectiveness in supporting recovery of endurance performance and neuromuscular function during a short recovery period.

**Methods:** Fourteen physically active adults (7 women, mean ± SD age 33 ± 6 years) completed a randomized crossover study. On two separate visits, participants performed countermovement jump testing and an incremental cycling test to exhaustion, followed by 1 hour of cycling at 50% of maximal power output. Immediately after exercise, participants consumed either Product 1 or Product 2 (50 g powder mixed with 400 mL water) in randomized order. After a 2-hour recovery period, the jump and cycling tests were repeated. Changes in maximal power output, VO_2_peak, and countermovement jump height from pre- to post-recovery were compared between conditions using crossover-design ANOVA.

**Results:** No carryover or period effects were observed. The decline in 2-minute maximal power output was similar between Product 1 and Product 2 (estimated mean ± SE 12.4 ± 2.8 W vs. 12.7 ± 2.8 W; estimated mean difference 0.25 W, 95% CI −8.41 to 8.92; p=0.95). Likewise, reductions in VO_2_peak did not differ between the products (1.73 ± 0.50 ml/kg/min vs. 1.43 ± 0.50 ml/kg/min; estimated mean difference -0.30 ml/kg/min, 95% CI −1.51 to 0.92; p=0.61). Countermovement jump height decreased by 0.6 ± 0.2 cm with Product 1 and 0.7 ± 0.2 cm with Product 2, with no significant difference between treatments (estimated mean difference 0.1 cm, 95% CI −0.6 to 0.8; p=0.77).

**Conclusions:** A recovery drink containing a glucose-galactose carbohydrate blend was as effective as a commercially available maltodextrin-based recovery drink in supporting short-term recovery of endurance capacity, aerobic performance, and countermovement jump performance. These findings suggest that glucose-galactose and maltodextrin-based formulations provide comparable recovery benefits during a 2-hour recovery period in physically active adults.

## INTRODUCTION

Athletes and active sports enthusiasts commonly optimize training responses with nutritional supplements, including recovery drinks (Burke, et al. 2018). These products typically contain varying amounts of carbohydrates and protein, and the sources of these energy-providing nutrients vary. Among athletes, training is commonly performed twice a day, inducing additional nutritional needs to the body. On these intensive training days, it is important to be able to recover well between the two sessions. There are versatile products on the market which are aimed at enhancing recovery. Prior research has e.g. suggested that postexercise galactose-glucose co-ingestion or galactose-only ingestion resulted in a lower rate of skeletal-muscle glycogen replenishment compared with glucose-only ingestion (Podlogar, et al. 2023). On the other hand, Décombaz et al. (2011) found that maltodextrin (glucose polymer) combined with fructose or galactose was twice as effective as maltodextrin combined with glucose in restoring liver glycogen content. Stannard et al. (2009) had well-trained cyclists to perform 120-min cycling at 65% VO2max followed immediately by a self-paced time-trial while ingesting galactose-only, galactose-glucose or glucose-fructose solution. While ingesting galactose-only solution led to inferior time-trial performance, there was no difference between galactose-glucose and glucose-fructose solutions. This study aimed to compare recovery of incremental endurance capacity and countermovement jump height between one newly developed recovery drink containing glucose and galactose for carbohydrate replenishment (product 1) and one popular recovery drink already on the market (product 2) with maltodextrin as the primary carbohydrate. Our hypothesis was that recovery of performance would be similar between the two products.

## METHODS

### Participants

A cross-over study comparing two recovery drinks was conducted from December 2025 to March 2026. The study participants were recruited using the following recruitment channels: 1) Cycling and triathlon clubs (Rynkeby, Triathlon Finland, Turku-Challenge, Turku Sports Club / Cycling and Triathlon). Recruitment was completed via email on 6^th^ and 14^th^ of November 2025. 2) Fitness testing customers of the Paavo Nurmi Centre. Newsletter, social media posts on 21^st^ of November. 3) Staff of the University of Turku and Turku University of Applied Sciences. Intranet, on 8^th^ of December. The inclusion criteria were age 18–45 years, good health status (no recent infections or other illnesses), being physically active or an athlete, and absence of milk allergy or lactose intolerance.

A total of 17 subjects were recruited for the study. Two participants had to drop-out due to scheduling conflicts, and one could not finish the protocol on the first visit and was excluded from the study. The total of 14 subjects (7 women, age 33 ± 6 years, height 173 ± 9 cm, weight 76.6 ± 11.7 kg) completed the study.

### Test protocol

Participants attended the testing facility on two separate days within a 2-month period. On the first visit, participants signed an informed consent. After that, both visits followed the same protocol apart from the differing recovery drink (product 1 or 2).

First the participants’ height was measured using portable stadiometer (Koulukalusto, Salo, Finland) and weight was measured using InBody 720 bioimpedance body composition analyzer (Biospace, Seoul, Korea). Thereafter the participants performed a 5-minute warm-up on a cycle ergometer (Ergoline Ergoselect 200 P, Ergoline GmbH, Bitz, Germany). Men warmed up with 80 W and women with 60 W resistance. The warm-up also included two countermovement jumps with submaximal effort.

After warm-up, the participants completed five countermovement jumps on a light mat (Microgate Optojump, Microgate Srl, Bolzano, Italy) of which the average of three best jumps was used as a result. Thereafter an incremental cycling test to exhaustion was performed. Men began the test with 50 W and resistance was increased 30 W every two minutes. Women began the test with 40 W resistance and resistance increased 20 W every two minutes. Subjects were instructed to keep the pedaling cadence between 70 and 100 rounds per minute (rpm), and the test ended when the cadence dropped below 70 rpm. During the test respiratory gases were measured using breath-by-breath respiratory gas analyzer (Vyntus CPX, Vyaire Medical GmbH, Höchberg, Germany) and the participants informed their ratings of perceived effort at the end of each 2-minute stage by adjusting the board attached to the ergometer. After the end of the incremental cycling test, the participants had a 5-minute cool-down with warm-up resistance and a 5-10-minute passive rest.

Next the participants completed 1-hour constant effort cycling on a cycle ergometer (Ergoline Ergoselect 100, Ergoline GmbH, Bitz, Germany) with resistance corresponding 50% of the 3-minute maximal power achieved during the incremental cycling test. After this, the participants drank 50g of either product 1 or product 2 mixed with 400ml of water in a randomized order. After completing the 1-hour cycling, the participants had a 2-hour break. Following the break, the participants performed the same warm-up protocol, countermovement jumps and incremental cycling test as before the break.

### Recovery drinks – containing per 100 g

|  | Product 1: Lactose-free Valio Eila PRO powder (new product)* | Product 2: Recovery drink already on the market |
|---|---|---|
| Energy, kJ (kcal) | 1529 (370) | 1525 (364) |
| Fat, g | 0.9 | 3.9 |
| Carbohydrates, g | 41.2 (sugars 41.2) | 40 (5.9) |
| Lactose, g | <0.1 | 4 |
| Fibre, g | 0 | - |
| Protein, g | 47 | 44 |
| Salt, g | 1.15 | 1.5 |

\* Product 1 was additionally supplemented with acesulfame K and sucralose.

### Statistical analyses

Normality of the data was assessed using histograms, Q–Q plots, and the Shapiro–Wilk test. As the data were normally distributed, parametric analyses were applied. The differences between the products were analysed using a univariate ANOVA model for a crossover design, including product, period and sequence as fixed factors. Carryover and period effects were evaluated via the sequence and period factors, respectively. Results are presented as estimated means ± standard error (SE), with differences between the products expressed as estimated mean differences (product 1 – product 2), 95% confidence intervals (CI), and p-values. Statistical significance was set at p < 0.05.

## RESULTS

When assessing the effects of the recovery drinks on different parameters, no carryover (p>0.05) or period effects (p>0.05) were observed. The estimated decrease (mean ± SE) in the 2-minute maximum power output between PRE and POST test was 12.4 ± 2.8 W with product 1 and 12.7 ± 2.8 W with product 2. The estimated mean difference in the change (product 1 – product 2) was 0.25 W (95% CI −8.41 to 8.92), indicating no significant difference between the drinks (p=0.95). Similarly, the decrease in 60-second VO_2_peak between PRE and POST test was 1.73 ± 0.50 ml/kg/min with product 1 and 1.43 ± 0.50 ml/kg/min with product 2. The estimated mean difference was -0.30 ml/kg/min (95% CI −1.51 to 0.92), with no statistically significant effect observed (p=0.61). Countermovement jump height decreased by 0.6 ± 0.2 cm with product 1 and 0.7 ± 0.2 cm with product 2. The estimated mean difference was 0.1 cm (95% CI −0.6 to 0.8), which was not statistically significant (p = 0.77). The results are illustrated in Figures 1–3.

**FIGURE 1.**
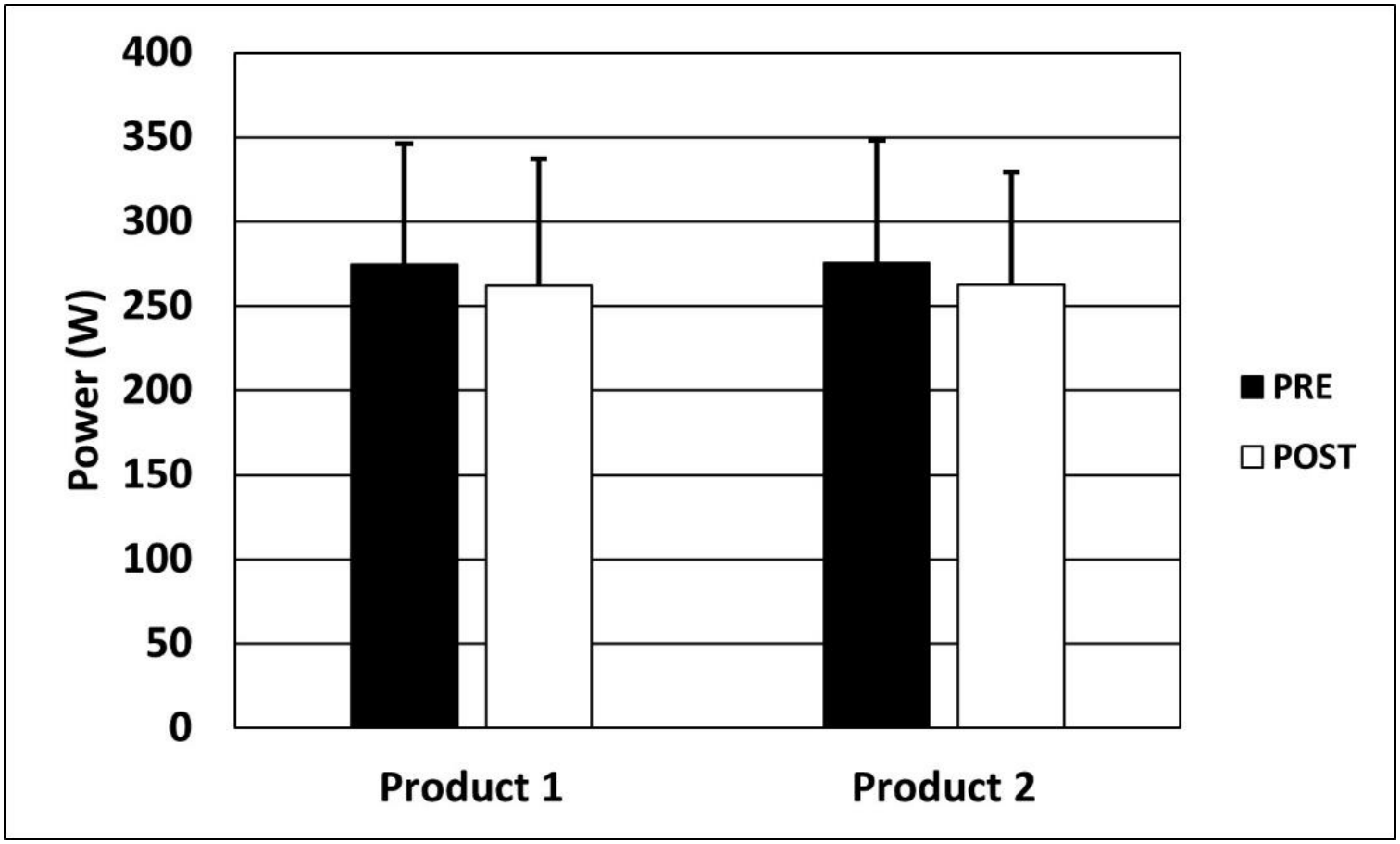
2-minute maximum power achieved during incremental cycling test. Product 1 = newly developed recovery drink, Product 2 = recovery drink already on the market, PRE = before 1-hour constant power cycling, POST = after 1-hour constant power cycling. Results presented as mean (SD).

**FIGURE 2.**
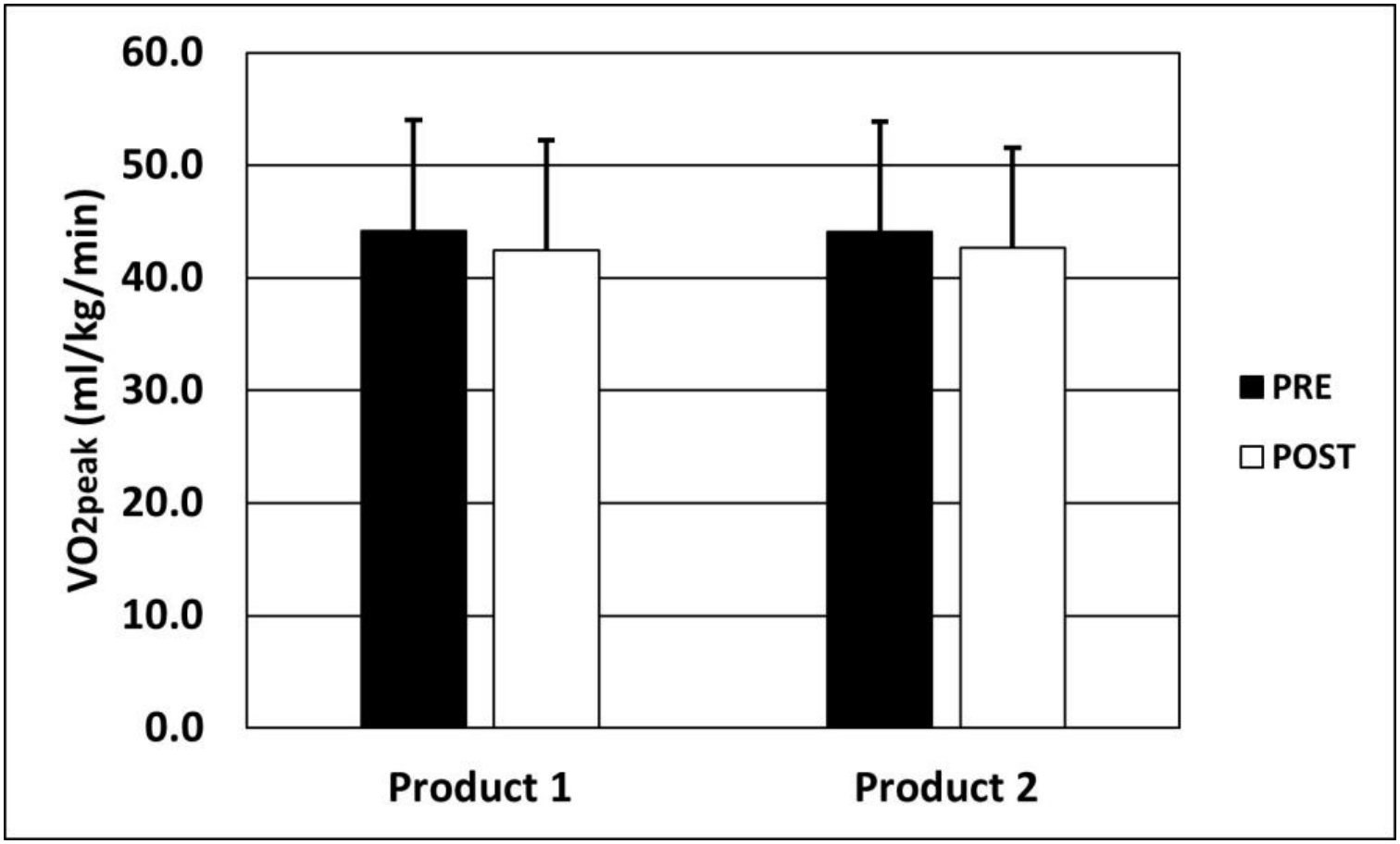
VO_2peak_ achieved during incremental cycling test. Product 1 = newly developed recovery drink, Product 2 = recovery drink already on the market, PRE = before 1-hour constant power cycling, POST = after 1-hour constant power cycling. Results presented as mean (SD).

**FIGURE 3.**
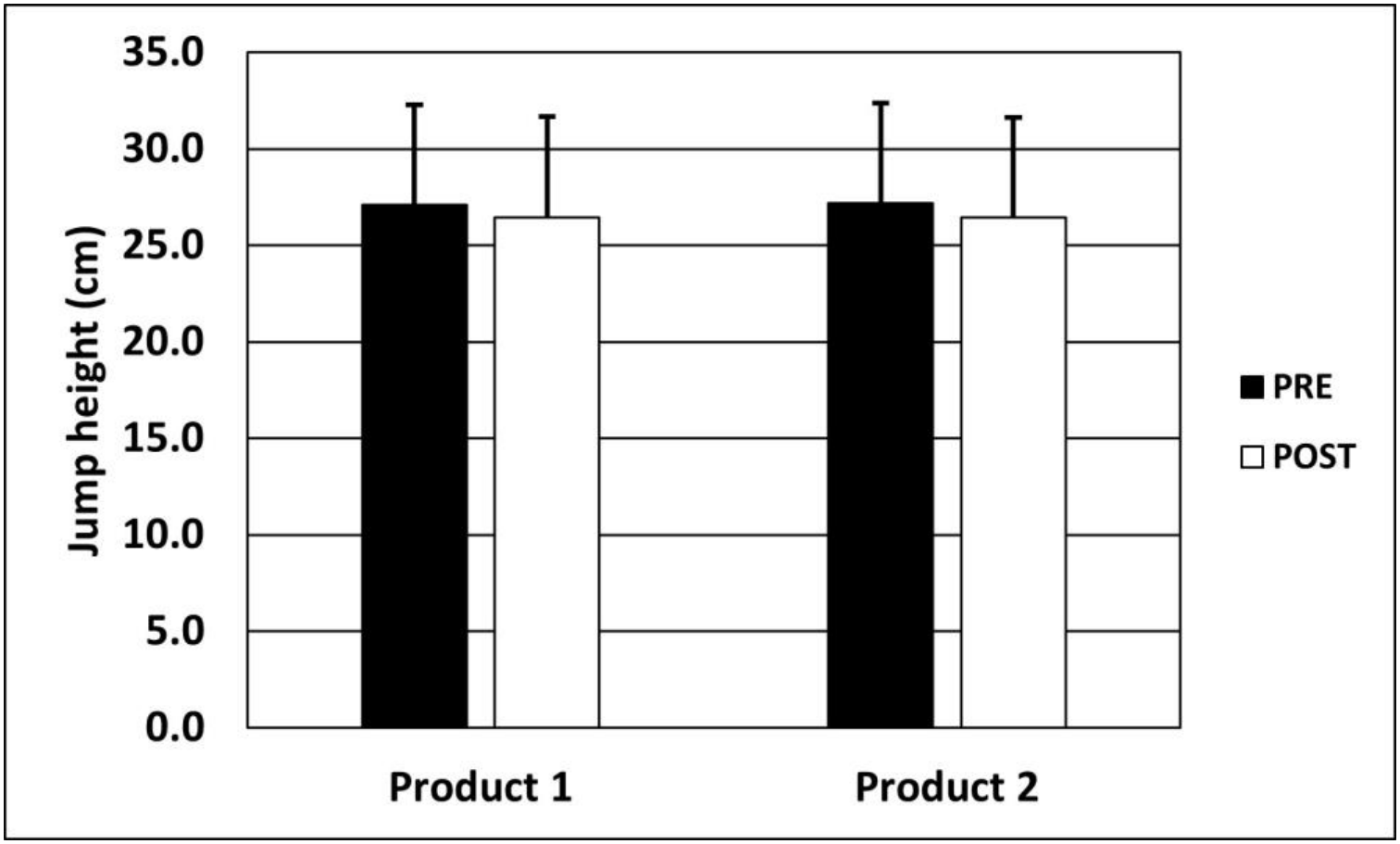
Countermovement jump height. Product 1 = newly developed recovery drink, Product 2 = recovery drink already on the market, PRE = before 1-hour constant power cycling, POST = after 1-hour constant power cycling. Results presented as mean (SD).

## DISCUSSION

As hypothesized, the recovery of endurance performance, peak oxygen consumption and countermovement jump height were similar between the two recovery drinks. Similar to our study, Stannard et al. (2009) found that there was no difference in cycling time-trial performance after 120-min cycling at 65% VO2max when consuming either glucose-galactose or glucose-fructose drink. Even though prior research has found that galactose-glucose co-ingestion might be inferior to glucose only in replenishment of skeletal-muscle glycogen (Podlogar et al. 2023), addition of galactose might enhance liver glycogen synthesis compared glucose only (Décombaz et al. 2011). Performance did not recover fully with either, but the reduction in performance can be considered small. The recovery might have been improved with a larger dose of the recovery product/drink. For example, Goldstein et al. (2023) found that approximately one liter recovery drink containing either 1.2 g/kg body weight carbohydrate or 0.8 g/kg body weight carbohydrate and 0.4 g/kg body weight protein was sufficient to restore endurance capacity. Limitations of the study include a rather small number of participants - typical for such study designs - while the key strengths entail robust methodology to assess exercise capacity. In the future, larger studies are thus warranted to confirm these findings and to investigate the effects of different carbohydrate doses and formulations on exercise recovery. Taken together, this study indicates that the newly developed recovery drink containing glucose-galactose carbohydrate mix was as effective as the popular recovery drink containing mainly maltodextrin in supporting the recovery of endurance and jump performance.

## Data Availability

The applied data are not openly available. Researchers interested in data availability/research collaboration may contact Anu Turpeinen or Ella Koivuniemi.

## Acknowledgements

This study was approved by the Health Care Division of the Ethics Committee for Human Sciences at the University of Turku (Case Number TY/653/2025).

Written informed consent to take part in the study has been obtained from all participants.

The study was financially supported by Valio Ltd, R&D, Helsinki, Finland.

## Unique Identifier

ClinicalTrials.gov-NCT07961395

